# Younger age at diagnosis and Excess of High-risk disease in World Trade Center-exposed Multiple Myeloma

**DOI:** 10.64898/2026.12.07.26369879

**Authors:** Maria Victoria del Rosal, Yuki Joyama, Stephanie Tuminello, Sundar Jagannath, Samir Parekh, Emanuela Taioli, Santiago Thibaud

## Abstract

Multiple myeloma (MM) is a recognized World Trade Center (WTC)-related cancer, but whether WTC exposure is associated with a distinct MM phenotype remains unclear. We retrospectively compared clinical and cytogenetic features of 110 WTC-exposed patients with MM with those of 2,094 non-exposed MM patients treated at a single center. Median time from WTC exposure to MM diagnosis was 16.3 years (range: 3.6–24.1). WTC-exposed patients were younger at diagnosis (mean, 57.8 vs 62.5 years; difference adjusted for sex and race, −4.7 years; 95% CI, −6.7 to −2.6; P<.001). High-risk MM, assessed using the 2025 IMS–IMWG criteria, was more frequent among WTC-exposed patients (26.2% vs 19.3%; adjusted odds ratio, 1.62; 95% CI, 1.02–2.56; P=.041). Additional primary malignancies were also significantly more prevalent (30.0% vs 18.2%; adjusted prevalence ratio, 1.97; 95% CI, 1.46–2.65; P<.001). Associations remained directionally consistent across sensitivity analyses. In the largest WTC-exposed MM cohort reported to date, exposure was associated with younger age at MM diagnosis, more frequent high-risk disease, and a greater burden of additional primary malignancies. These findings suggest that WTC exposure may influence MM phenotype in addition to disease risk.

**Key Points:**

- In the largest WTC-exposed MM cohort to date, exposure was associated with younger age at MM diagnosis and a greater burden of additional primary malignancies.
- Enrichment for high-risk MM suggests that WTC exposure may influence disease phenotype beyond its association with MM risk.

**Visual abstract. Clinical and cytogenetic phenotype of WTC-exposed multiple myeloma:** Among 2,204 patients with MM and diagnostic FISH, 110 were WTC-exposed and 2,094 were non-exposed. WTC-exposed patients were diagnosed at a younger age, more frequently had high-risk disease, with del(17p) in the same direction, and had a greater burden of additional primary malignancies.
aOR, adjusted odds ratio; aPR, adjusted prevalence ratio; CI, confidence interval; FISH, fluorescence in situ hybridization; MM, multiple myeloma; WTC, World Trade Center.

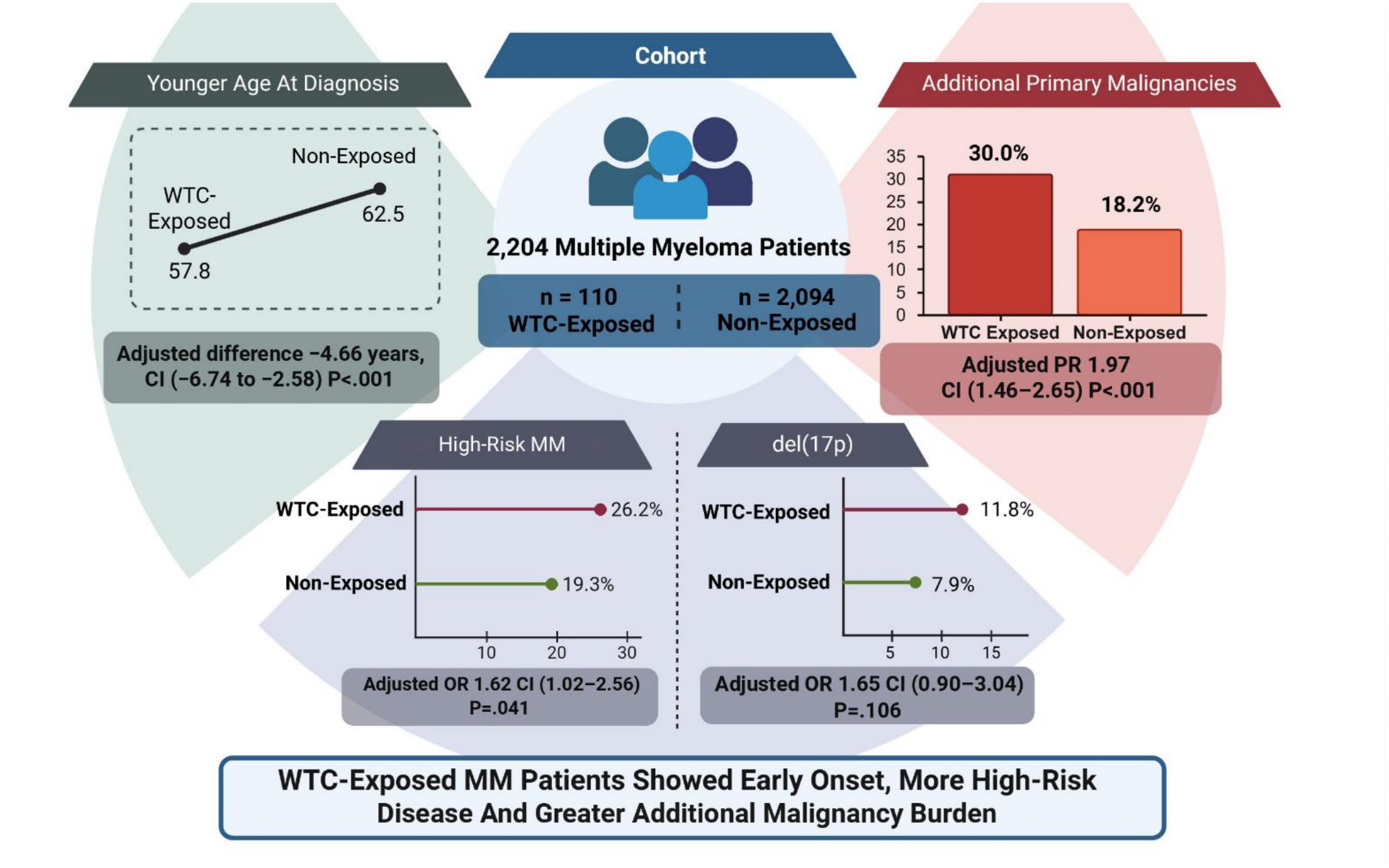

## Introduction

The World Trade Center (WTC) collapse exposed responders and nearby residents to a complex mixture of carcinogens.^1,2^ Multiple myeloma (MM) is a recognized WTC-related cancer,^3–5^ and studies of exposed workers have reported an excess of MM at younger ages and a higher prevalence of monoclonal gammopathy of undetermined significance. ^6,7^

WTC exposure has also been associated with multiple primary malignancies and adverse tumor features in prostate and thyroid cancers.^8–10^ These findings suggest that exposure may influence cancer phenotype beyond incidence. Such associations could have clinical implications in MM, where cytogenetic abnormalities inform risk stratification,^11,12^ and additional primary malignancies can affect treatment selection and trial eligibility.

The clinical and cytogenetic phenotype of WTC-exposed MM remains poorly characterized. We compared 110 WTC-exposed and 2,094 non-exposed patients with MM evaluated at the same institution. We hypothesized that WTC exposure would be associated with younger age at diagnosis, more frequent high-risk disease, and a greater burden of additional primary malignancies.

## Methods

### Study design and population

We conducted a retrospective single-center study comparing WTC-exposed and non-exposed patients with MM evaluated at Mount Sinai. WTC-exposed patients were identified through the institutional WTC Data Center. Patients were classified as non-exposed after electronic health record review found no documented WTC exposure and no record of WTC-related healthcare coverage. Eligibility required MM confirmed by International Myeloma Working Group (IMWG) criteria and available cytogenetic data at diagnosis. The institutional review board approved the study with a waiver of informed consent (IRB 26-01026).

### Variables and definitions

We characterized clinical and cytogenetic features, with age at MM diagnosis, high-risk disease status, and additional primary cancer diagnoses prespecified as primary variables of interest. High-risk MM was classified according to the 2025 International Myeloma Society–IMWG criteria using qualifying cytogenetic abnormalities or β2-microglobulin ≥5.5 mg/L with creatinine <1.2 mg/dL.^11^ Del(17p) required a clonal fraction >20%. Patients without high-risk cytogenetic findings and with insufficient biochemical data were considered unclassifiable and excluded only from analyses requiring high-risk disease classification. Latency was calculated from September 11, 2001 to MM diagnosis. Additional primary malignancies included cancers distinct from MM diagnosed before or after MM; only cancers diagnosed after September 11, 2001 were counted in exposed patients.

### Statistical analysis

Groups were compared using Wilcoxon rank-sum, chi-square, or Fisher exact tests. Race/ethnicity was categorized as White, Black, Hispanic, or Other. Age at diagnosis was analyzed using linear regression adjusted for sex and race/ethnicity. High-risk MM and individual cytogenetic abnormalities were analyzed using logistic regression; additional malignancies were analyzed using robust Poisson regression to estimate prevalence ratios. These models were adjusted for age at diagnosis, sex, and race/ethnicity. Benjamini-Hochberg false discovery rate correction was applied separately to the three primary outcomes (age at MM diagnosis, high-risk disease status and additional primary cancer diagnoses) and the seven exploratory cytogenetic abnormalities: t(11;14), t(4;14), t(14;16), t(14;20), 1q gain/amplification, del(1p), and del(17p).

To address demographic differences, we performed 1:10 nearest-neighbor propensity-score matching based on sex and race/ethnicity. Covariate balance was assessed using absolute standardized mean differences, and matched analyses used cluster-robust standard errors by matched set. Age analyses addressed birth cohort and calendar period by restricting non-exposed patients to the exposed patients’ age range on September 11, 2001 and adjusting for diagnosis year. Separate analyses used cytogenetic criteria alone to assess dependence on the biochemical high-risk criterion, and excluded non-melanoma skin cancers to assess their contribution to the malignancy association. To address potential confounding by prior cancers and their treatment, primary analyses were repeated among patients without malignancies preceding MM, counting only additional cancers diagnosed after MM.

## Results and Discussion

The study included 2,204 patients with MM, of whom 110 were WTC-exposed and 2,094 non-exposed **(Table 1)**. WTC-exposed patients were more often male (74.5% vs 53.6%; P<.001), reflecting the responder population, and did not differ significantly from non-exposed patients in racial/ethnic composition. MM was diagnosed a median of 16.3 years after WTC exposure (IQR, 13.1–19.1).

**Table 1.**
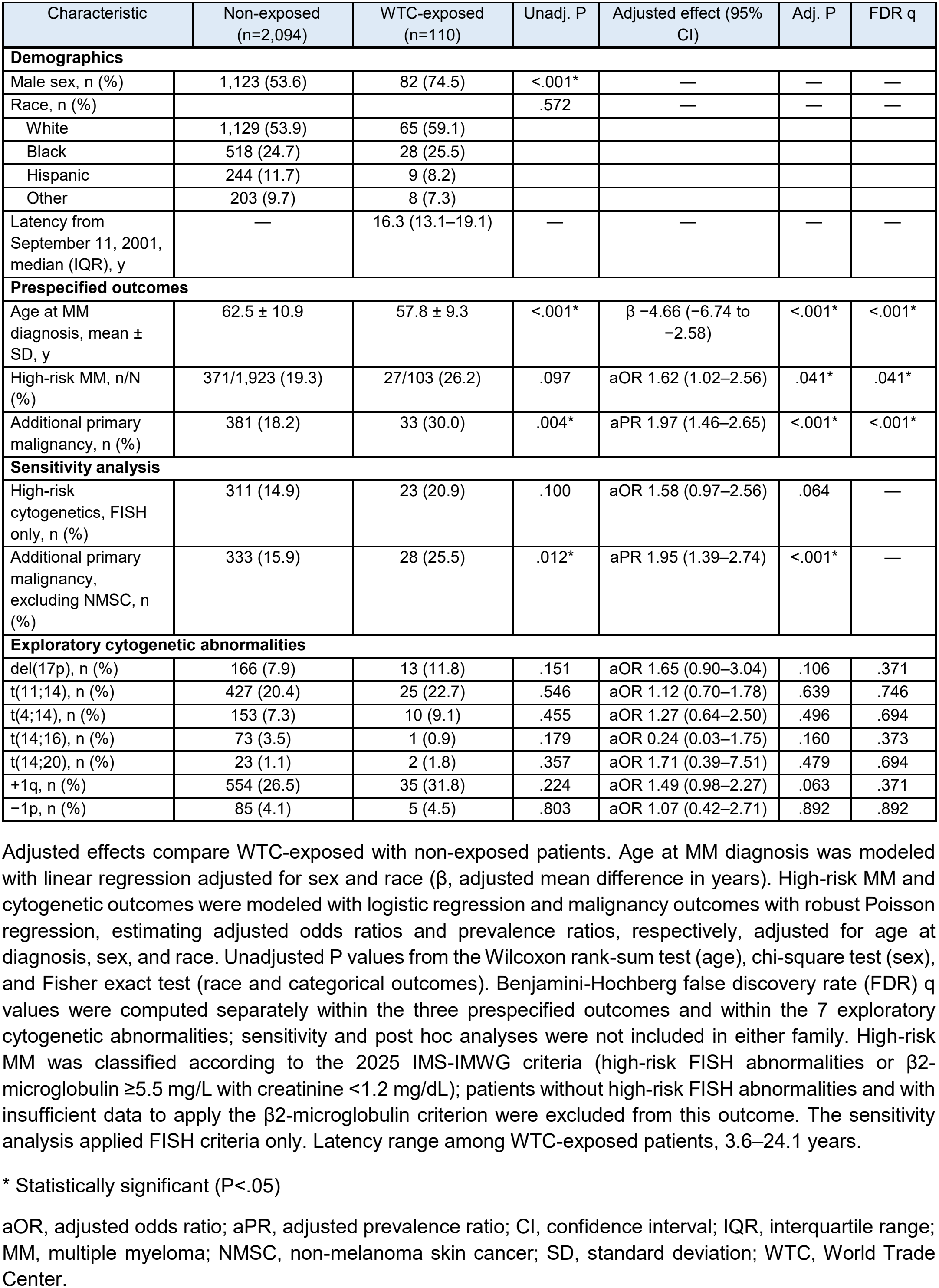
Patient characteristics and outcomes by WTC exposure status.

WTC-exposed patients were diagnosed with MM at a significantly younger age (mean 57.8 vs 62.5 years; adjusted difference −4.66 years; 95% CI −6.74 to −2.58; P<.001; **Table 1**). The difference persisted after propensity-score matching and after restricting the comparison group’s age range and adjusting for diagnosis year (**Supplementary Table S1**). Our results extend earlier reports of excess MM among responders younger than 45 years^6^ and a higher prevalence of MGUS in exposed workers.^7,13^ Younger age at diagnosis has also been reported for prostate and thyroid cancers, melanoma, and non-Hodgkin lymphoma among WTC-exposed firefighters^14^. These observations raise the possibility that genotoxic injury may contribute to cancer initiation or accelerate progression, although this mechanism remains unproven. Individual susceptibility in WTC-exposed patients remains poorly understood and may be influenced by germline predisposition,^15,16^ lifestyle/environmental factors^17^ or other unidentified determinants.

High-risk MM was more frequent among WTC-exposed patients (26.2% vs 19.3%; aOR, 1.62; 95% CI, 1.02–2.56; P=.041; **Table 1**). The association was similar after propensity-score matching (**Supplementary Table S1**) and after excluding patients with malignancies preceding MM to limit potential confounding by prior genotoxic therapy (**Supplementary Table S2**). Del(17p) and 1q gain/amplification, both components of the high-risk definition, were also numerically more frequent with WTC exposure, but no individual cytogenetic abnormality was significant after FDR correction (**Table 1**). The association between WTC exposure and high-risk MM was modest and requires replication, but it was consistent across every model and parallels the more aggressive features reported for thyroid and prostate cancer in responders.^9,10^ While a prior whole-genome sequencing study of nine WTC-exposed plasma cell neoplasms found no distinctive driver landscape or mutational signature relative to comparison cohorts^18^, only three of these patients had active disease, limiting conclusions about the genomic phenotype of WTC-exposed MM. Increased clonal hematopoiesis in WTC responders, including lymphoid-associated mutations, suggests that exposure may influence hematopoietic clonal selection.^19,20^ Whether similar processes contribute to plasma cell transformation or progression to MM warrants further investigation. Larger genomic studies focused on WTC-MM are needed.

Additional primary malignancies were more frequent among WTC-exposed patients (30.0% vs 18.2%; adjusted prevalence ratio [aPR], 1.97; 95% CI, 1.46–2.65; P<.001; **Table 1**). The association remained highly significant after propensity-score matching (**Supplementary Table S1**), and in sensitivity analyses excluding non-melanoma skin cancers (**Table 1**) and cancers diagnosed before MM diagnosis (**Supplementary Table S2**). Among MM patients with additional malignancies, two or more were more common with WTC exposure (36.4% vs 16.5%; **Figure 1A**; **Supplementary Table S3**). Apart from NMSC, prostate and breast cancers were most frequent (**Figure 1B**; **Supplementary Table S4**). These findings extend reports of excess multiple primary cancers among male WTC responders to patients with MM.^8^ Shared carcinogenic exposure and closer surveillance within WTC programs may both contribute, although persistence after excluding NMSC suggests that skin cancer detection alone does not account for the association. Because additional cancers influence treatment selection, trial eligibility, and survivorship care, WTC-exposed patients with MM may benefit from systematic screening for them.

**Figure 1.**
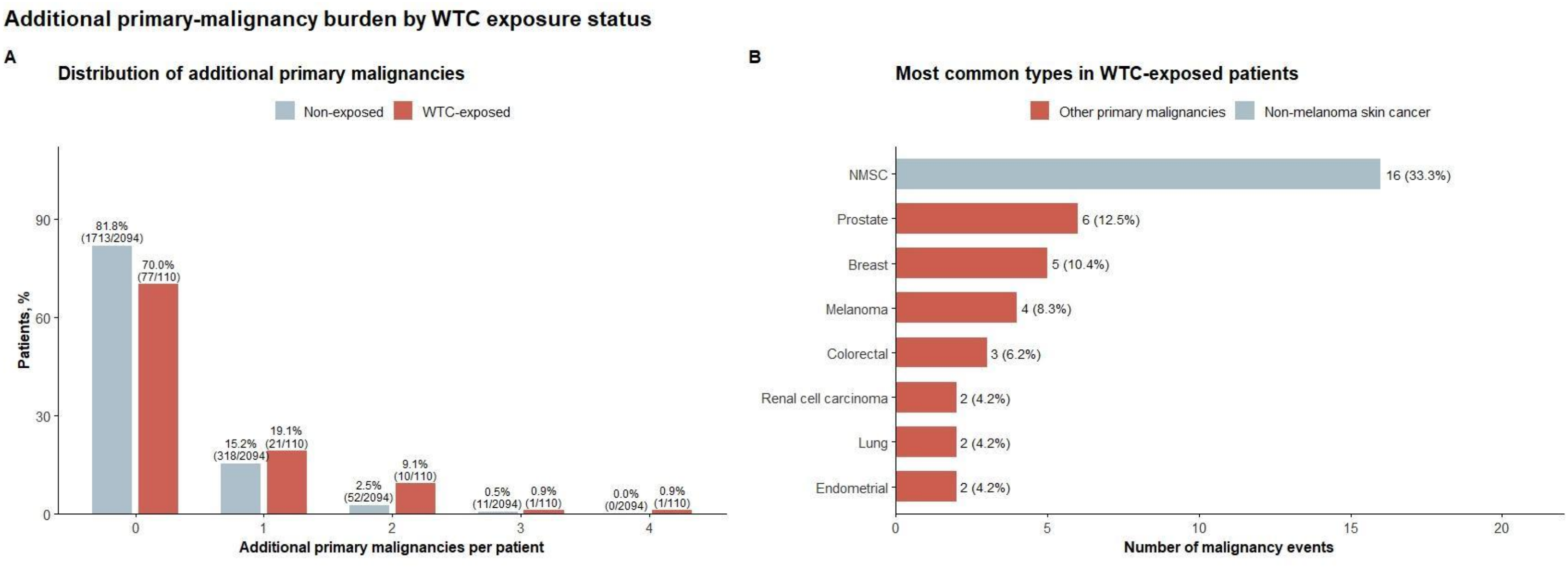
Additional primary-malignancy burden by WTC exposure status. **Panel A:** Distribution of the number of additional primary malignancies per patient among WTC-exposed and non-exposed patients with MM. Percentages were calculated using the full cohort denominator within each exposure group. **Panel B:** Most common additional primary malignancy types among WTC-exposed patients. Labels indicate the number and percentage of the 48 total additional malignancy events recorded in the WTC-exposed cohort. NMSC included basal cell carcinoma, cutaneous squamous cell carcinoma, and explicitly recorded non-melanoma skin cancer; squamous cell carcinomas of noncutaneous sites were classified according to their anatomical site. Only categories with at least two events among WTC-exposed patients are shown.

This study has limitations. Our retrospective, single-center design may introduce referral bias and residual confounding by other exposures. Although the exposed cohort was the largest reported to date, its relatively small size still limited precision for comparisons of individual cytogenetic abnormalities across groups. Exposure intensity and duration were not incorporated into the analyses, and undocumented exposure among comparison patients cannot be excluded. The age difference persisted in sensitivity analyses, but underlying age distributions and surveillance may still contribute to younger diagnosis. Cytogenetic data also provide only a partial view of tumor biology. Additional-malignancy analyses used different calendar windows and did not account for time at risk or treatment exposure, limiting our ability to distinguish biological susceptibility from differences in ascertainment, follow-up, or therapy.

In the largest WTC-exposed MM cohort reported to date, exposure was associated with younger age at diagnosis, more frequent high-risk disease, and a greater burden of additional malignancies. These findings have implications for risk assessment and survivorship care in WTC-exposed patients and suggest that environmental exposures may influence MM phenotype as well as incidence. Longitudinal studies linking detailed exposure histories with germline and tumor profiling could clarify why some exposed individuals develop MM, what shapes their disease, and how these differences affect outcomes.

## Data Availability

Deidentified participant data supporting the findings of this study are available from the corresponding author upon reasonable request, subject to institutional review board approval and execution of a data use agreement with the Icahn School of Medicine at Mount Sinai. Data pertaining to WTC-exposed patients may additionally require approval from the World Trade Center Health Program.

---

**Supplementary Table S1.** Sensitivity analyses: propensity-score matching and age at diagnosis.

| A. Propensity-score matching on sex and race (110 WTC-exposed matched 1:10 to 1,100 non-exposed patients) |  |  |  |  |
| **Outcome** | **Effect (95% CI)** | **P** |  |  |
|---|---|---|---|---|
| **Age at MM diagnosis, y** | Mean difference −5.14 (−7.06 to −3.23) | <.001 * |  |  |
| **High-risk MM** | OR 1.64 (1.03–2.63) | .038 * |  |  |
| **High-risk cytogenetics, FISH only** | OR 1.64 (0.99–2.70) | .055 |  |  |
| **Additional primary malignancy** | PR 1.41 (1.04–1.90) | .025 * |  |  |
| **Additional primary malignancy, excluding NMSC** | PR 1.39 (0.99–1.94) | .058 |  |  |
| **del(17p)** | OR 1.81 (1.01–3.23) | .046 * |  |  |
| **B. Age at MM diagnosis accounting for birth cohort and calendar year** |  |  |  |  |
| **Analysis** | **WTC-exposed / non-exposed, n** | **Mean age, y (WTC vs non-exposed)** | **Adjusted difference, y (95% CI)** | **P** |
| **Primary model** | 110 / 2,094 | 57.8 vs 62.5 | −4.66 (−6.74 to −2.58) | <.001* |
| **Non-exposed restricted to responders' age range on September 11, 2001** | 110 / 1,893 | 57.8 vs 60.9 | −3.14 (−4.94 to −1.33) | <.001* |
| **Adjusted for calendar year of diagnosis** | 110 / 2,094 | 57.8 vs 62.5 | −4.01 (−6.05 to −1.97) | <.001* |
| **Restricted and adjusted for calendar year** | 110 / 1,893 | 57.8 vs 60.9 | −2.43 (−4.17 to −0.68) | .006* |

Nearest-neighbor 1:10 matching with exact matching on sex and race, without any age term. Covariate balance: absolute standardized mean difference before matching 0.480 (sex) and 0.017–0.127 (race categories); after matching <0.001 for all. High-risk MM was analyzed in the 103 WTC-exposed and 1,030 matched non-exposed patients with sufficient data. Effects were estimated within the matched cohort with cluster-robust standard errors by matched subclass, as mean difference (linear), odds ratio (logistic), or prevalence ratio (Poisson).
\* Statistically significant (p<0.05)
Linear regression adjusted for sex and race. Restriction retained non-exposed patients whose age on September 11, 2001, calculated from date of birth, fell within the range observed among WTC-exposed patients. Calendar year of MM diagnosis was entered as a continuous term.
CI, confidence interval; MM, multiple myeloma; NMSC, non-melanoma skin cancer; OR, odds ratio; PR, prevalence ratio; WTC, World Trade Center.
\* Statistically significant (p<0.05)

**Supplementary Table S2.** Analyses restricted to patients without a malignancy diagnosed before MM.

| **Outcome** | **Analysis** | **WTC-exposed / non-exposed, n** | **Effect (95% CI)** | **P** |
|---|---|---|---|---|
| **Malignancy diagnosed after MM** | Unadjusted | 94 / 1,837 | 17 (18.1%) vs 124 (6.8%) | <.001* |
| **Malignancy diagnosed after MM** | Adjusted for age, sex, and race | 94 / 1,837 | aPR 2.61 (1.63–4.17) | <.001* |
| **Malignancy diagnosed after MM** | Propensity-score matched 1:10 on sex and race | 94 / 940 | PR 2.13 (1.36–3.33) | .001* |
| **Age at MM diagnosis, y** | Adjusted for sex and race | 94 / 1,837 | β −4.35 (−6.55 to −2.14) | <.001* |
| **High-risk MM** | Adjusted for age, sex, and race | 88 / 1,681 | aOR 1.67 (1.02–2.74) | .041* |
| **High-risk cytogenetics, FISH only** | Adjusted for age, sex, and race | 94 / 1,837 | aOR 1.68 (1.01–2.79) | .047* |

Restricted to patients with no documented malignancy diagnosed before MM, which also excludes patients with potential prior genotoxic therapy. Malignancies diagnosed in the same calendar year as MM were either assumed to precede MM or excluded from the risk set; both definitions retained identical patients and gave identical results, and are reported once. Propensity-score matching used nearest-neighbor 1:10 matching on sex and race without any age term (absolute standardized mean difference <0.001 for both covariates), with cluster-robust standard errors by matched subclass.
aOR, adjusted odds ratio; aPR, adjusted prevalence ratio; β, adjusted mean difference; CI, confidence interval; MM, multiple myeloma; PR, prevalence ratio; WTC, World Trade Center.
\* Statistically significant (p<0.05)

**Supplementary Table S3.**
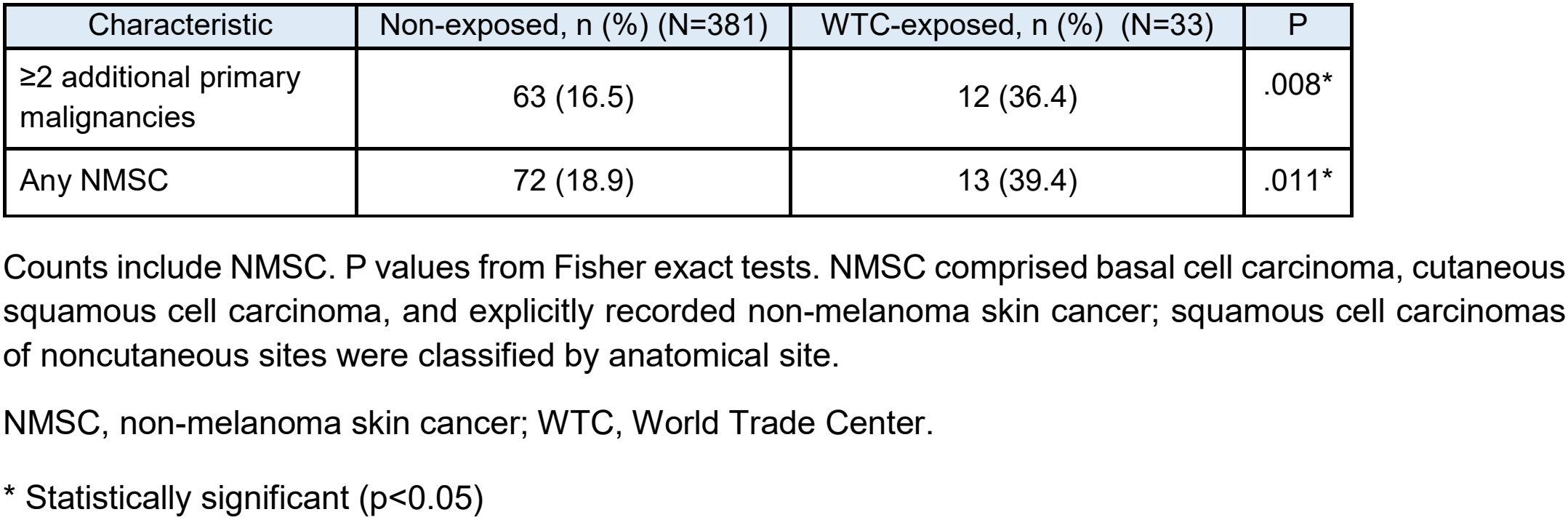
Burden of additional primary malignancies among patients with at least one additional primary malignancy.

| Characteristic | Non-exposed, n (%) (N=381) | WTC-exposed, n (%) (N=33) | P |
|---|---|---|---|
| ≥2 additional primary malignancies | 63 (16.5) | 12 (36.4) | .008* |
| Any NMSC | 72 (18.9) | 13 (39.4) | .011* |

Counts include NMSC. P values from Fisher exact tests. NMSC comprised basal cell carcinoma, cutaneous squamous cell carcinoma, and explicitly recorded non-melanoma skin cancer; squamous cell carcinomas of noncutaneous sites were classified by anatomical site.
NMSC, non-melanoma skin cancer; WTC, World Trade Center.
\* Statistically significant (p<0.05)

**Supplementary Table S4.** Types of additional primary malignancy by exposure group.

| **Malignancy type** | **Non-exposed, n (% of 455 events)** | **WTC-exposed, n (% of 48 events)** |
|---|---|---|
| **NMSC** | 80 (17.6) | 16 (33.3) |
| **Prostate** | 89 (19.6) | 6 (12.5) |
| **Breast** | 62 (13.6) | 5 (10.4) |
| **Melanoma** | 41 (9.0) | 4 (8.3) |
| **Colon** | 20 (4.4) | 3 (6.3) |
| **Lung** | 21 (4.6) | 2 (4.2) |
| **Renal cell carcinoma** | 18 (4.0) | 2 (4.2) |
| **Endometrial** | 13 (2.9) | 2 (4.2) |
| **Thyroid** | 21 (4.6) | 1 (2.1) |
| **CLL** | 14 (3.1) | 1 (2.1) |
| **Cervical** | 4 (0.9) | 1 (2.1) |
| **Gastric** | 4 (0.9) | 1 (2.1) |
| **Tongue** | 2 (0.4) | 1 (2.1) |
| **Liver** | 1 (0.2) | 1 (2.1) |
| **MALT lymphoma** | 0 (0.0) | 1 (2.1) |
| **Seminoma** | 0 (0.0) | 1 (2.1) |
| **Other\*** | 65 (14.3) | 0 (0.0) |
| **Total** | **455** | **48** |

Counts are recorded malignancy events; a patient with more than one malignancy contributes to more than one row. Percentages use the total number of events within each exposure group.
\*Other includes categories with no WTC-exposed events, each individually rare: urothelial/bladder, ovarian, sarcoma, esophageal, bone/spinal, gastrointestinal stromal tumor, pancreatic, acute lymphoblastic leukemia, anal, chronic myeloid leukemia, cholangiocarcinoma, diffuse large B-cell lymphoma, fallopian tube, neuroendocrine/carcinoid, pharyngeal, pheochromocytoma, salivary/parotid, and thymoma.
CLL, chronic lymphocytic leukemia; NMSC, non-melanoma skin cancer; WTC, World Trade Center

## Acknowledgements

The authors thank the World Trade Center Health Program Data Center at Mount Sinai for assistance in identifying WTC-exposed patients, and the WTC responders and community members for their participation.

## Ethics statement

Approval for this study was provided by the Institutional Review Board at the Icahn School of Medicine at Mount Sinai IRB #26-01026

